# Depression liability has a shared psychiatric and an adiposity-linked somatic component: a cross-system Mendelian randomisation phenome map

**DOI:** 10.64898/2026.12.09.26370030

**Authors:** Ming Ci, Ping Ya, Zhongwu Shi, Guisheng Zhang

## Abstract

**Background:** Liability to depression correlates genetically with many physical diseases, yet single-pair analyses disagree and no study has mapped that liability across domains with one instrument set.

**Methods:** Forty-nine independent depression variants (PGC-UKB, 807,553 participants) were applied to 36 FinnGen release-12 endpoints across five domains, excluding the MHC region, with Benjamini-Hochberg correction, a detectable-effect limit for every endpoint, reverse-direction analysis, leave-one-variant fragility testing and multivariable Mendelian randomisation with body mass index.

**Results:** Nineteen endpoints survived. Psychiatric links were largest and recovered in reverse (anxiety 1.94, generalised anxiety 1.93, bipolar disorder 1.77, alcohol dependence 1.66; reverse 1.12-1.19); somatic links were smaller and one-way (migraine 1.50, osteoporosis 1.30). In the shared instrument set, body mass index carried the cardiometabolic half (type 2 diabetes 1.19 to 1.03, hypertension 1.22 to 1.11), attenuated the psoriatic links by a quarter to a third, and left the pain, neurological and thyroid links unchanged. Rheumatoid arthritis, inflammatory bowel disease and multiple sclerosis were bounded nulls (1.05, 1.00, 1.09), and one MHC variant moved coeliac disease from 1.09 to 0.34.

**Conclusions:** Genetic liability to depression maps onto a shared psychiatric component and a smaller somatic component stratified by adiposity rather than onto a general inflammatory pathway.

## 1. Introduction

Depression is roughly twice as common in people with a physical illness as in the general population, and the excess is largest for chronic pain, cardiometabolic disease and immune-mediated conditions [1,2]. The dominant explanation is immunological: depression is described as a low-grade inflammatory state, and the shared blood transcriptomic signatures reported between depression and autoimmune disease are read as evidence that both conditions sit on one inflammatory axis [3,4]. Two features of that account are testable. First, if depression acts on physical illness through one route, the effect should be visible across the diseases that share the route rather than in a subset of them, and it should be visible in both directions wherever two traits share liability. Second, a blood signature that is offered as a mechanism should carry the causal estimate and should be present in the tissue where the disease is expressed.

Single-pair studies cannot answer either question, because each pair is tested with its own instrument set, its own significance threshold and its own choice of sensitivity analysis. When every pair is tested separately the literature accumulates both false positives and uninterpretable negatives: for rheumatoid arthritis two analyses found nothing in either direction [1,2], while a depression-psoriasis analysis reported a positive effect [3].

One instrument set applied to many endpoints removes that heterogeneity. The same variants, the same harmonisation rule, the same estimator and one correction for multiple testing produce a map rather than a collection of claims, and the comparison across domains becomes a result: a domain that is uniformly positive says something different from a domain where one disease is positive and its neighbours are null. This design has precedent. A phenome-wide study applied a 44-variant depression score to 925 outcomes in the UK Biobank and reported 25 associations, the strongest being anxiety (1.89) and sleep disorders (1.59) [5]; a second screened 24 gastrointestinal diseases across the UK Biobank, FinnGen and consortia and adjusted for body mass index, smoking and type 2 diabetes [6]. Both establish that depression liability reaches beyond the brain. Neither tested direction at scale, excluded the MHC region, or asked what the transcriptomic overlap that such analyses routinely report actually carries. Our aim is therefore replication in an independent population with an explicit adjudication rule, not a first map.

We therefore screened 36 endpoints across five domains with one depression instrument set, prespecified the endpoint definitions and the correction, and reported the detectable effect size for every endpoint so that nulls are bounded rather than merely non-significant. We then asked which associations run in both directions, whether any single variant or region controls the map, and whether adiposity carries part of the somatic effect.

## 2. Materials and Methods

### 2.1. Data sources

Depression summary statistics came from the PGC-UKB meta-analysis (807,553 participants, 102 loci) [7]. Endpoints came from FinnGen release 12 [8]. Endpoints were selected before analysis by domain and by a minimum of 2,000 cases: 14 immune-mediated, 6 metabolic, 6 psychiatric, 5 neurological and 5 cardiometabolic phenotypes, 36 of which were analysable (the type 1 diabetes file could not be retrieved). Case counts ranged from 2,469 to 154,630. Transcriptomic cohorts were GSE93272 (232 rheumatoid arthritis cases, 43 controls), GSE98793 (128 depression cases, 64 controls), GSE15573 (18 cases, 15 controls), GSE19738 (33 cases, 34 controls) and GSE14905 (33 lesional, 28 uninvolved and 21 normal skin samples).

### 2.2. Instrument selection

Variants were retained at p < 5 x 10^-8^, pruned to one per region (10 Mb) and then clumped on FinnGen release-12 linkage disequilibrium (r^2^ < 0.01). Forty-nine variants were carried forward (mean F 38.2, minimum 29.8).

### 2.3. Estimation

Effects were harmonised on alleles, with palindromic variants of intermediate frequency (0.42-0.58) removed. The primary estimate was inverse-variance weighted with the MHC region (chr6:25-34 Mb) excluded; an MHC-inclusive estimate, MR-Egger [9], Cochran Q and an MR-PRESSO-style outlier test [10] were run for every endpoint. Correction across endpoints used Benjamini-Hochberg at 5%. Reporting follows STROBE-MR [11].

### 2.4. Detectability

For each endpoint the minimum odds ratio detectable at 80% power was computed from the observed standard error, exp[(1.96 + 0.84) x SE]. This converts a null into a bound.

### 2.5. Direction

For every significant endpoint with at least four independent variants, the endpoint was instrumented (p < 5 x 10^-8^, regional pruning, FinnGen linkage-disequilibrium clumping) and applied to depression. Reverse estimates used the same harmonisation and estimator.

### 2.6. Fragility

Each significant endpoint was re-estimated after removing one variant at a time and after removing one 10 Mb region at a time. A flip was counted when the point estimate crossed 1.0 or when significance at 5% changed.

### 2.7. Multivariable model

Depression and body mass index were entered together as exposures, with variants for both traits (92 variants, conditional F 27.98). The model was fitted for every endpoint that had survived correction, not for a selected subset, and each endpoint was then classified by a rule fixed before fitting: shared liability if the reverse estimate was significant, adiposity-linked if at least 30% of the excess odds disappeared after adjustment and the adjusted estimate was no longer significant, borderline at 20-30%, and direct otherwise. The body mass index effect in the same model was recorded.

### 2.8. Blood transcriptome

Differential expression used probe-level mapping to genes, moderated t statistics with empirical Bayes variance shrinkage and Benjamini-Hochberg control. The shared set was defined at FDR < 0.05 and |log2FC| > 0.2 in both diseases, and a 57-gene score (47 up, 10 down) was tested in four cohorts with cross-validated and external discrimination.

### 2.9. Tissue transfer

The same score was computed in psoriatic skin (GSE14905) after within-cohort z-standardisation, comparing lesional with normal and with uninvolved skin, and per-gene changes were compared with the blood direction.

## 3. Results

### 3.1. Nineteen of 36 endpoints carry a signal

Nineteen endpoints survived correction (Figure 1B). The largest effects were psychiatric: anxiety disorders 1.94 (1.74-2.17), generalised anxiety 1.93 (1.58-2.34), bipolar disorder 1.77 (1.47-2.12) and alcohol dependence 1.66 (1.43-1.93). Pain and neurological phenotypes followed (migraine 1.50, 1.35-1.66; epilepsy 1.22, 1.07-1.40), then a group of somatic endpoints with effects between 1.10 and 1.30 (osteoporosis 1.30, sleep disorders 1.27, hypercholesterolaemia 1.23, ischaemic stroke 1.20, hypertension 1.19, atrial fibrillation 1.18, coronary heart disease 1.16, obesity 1.13, autoimmune hypothyroidism 1.11, type 2 diabetes 1.10).

**Figure 1.**
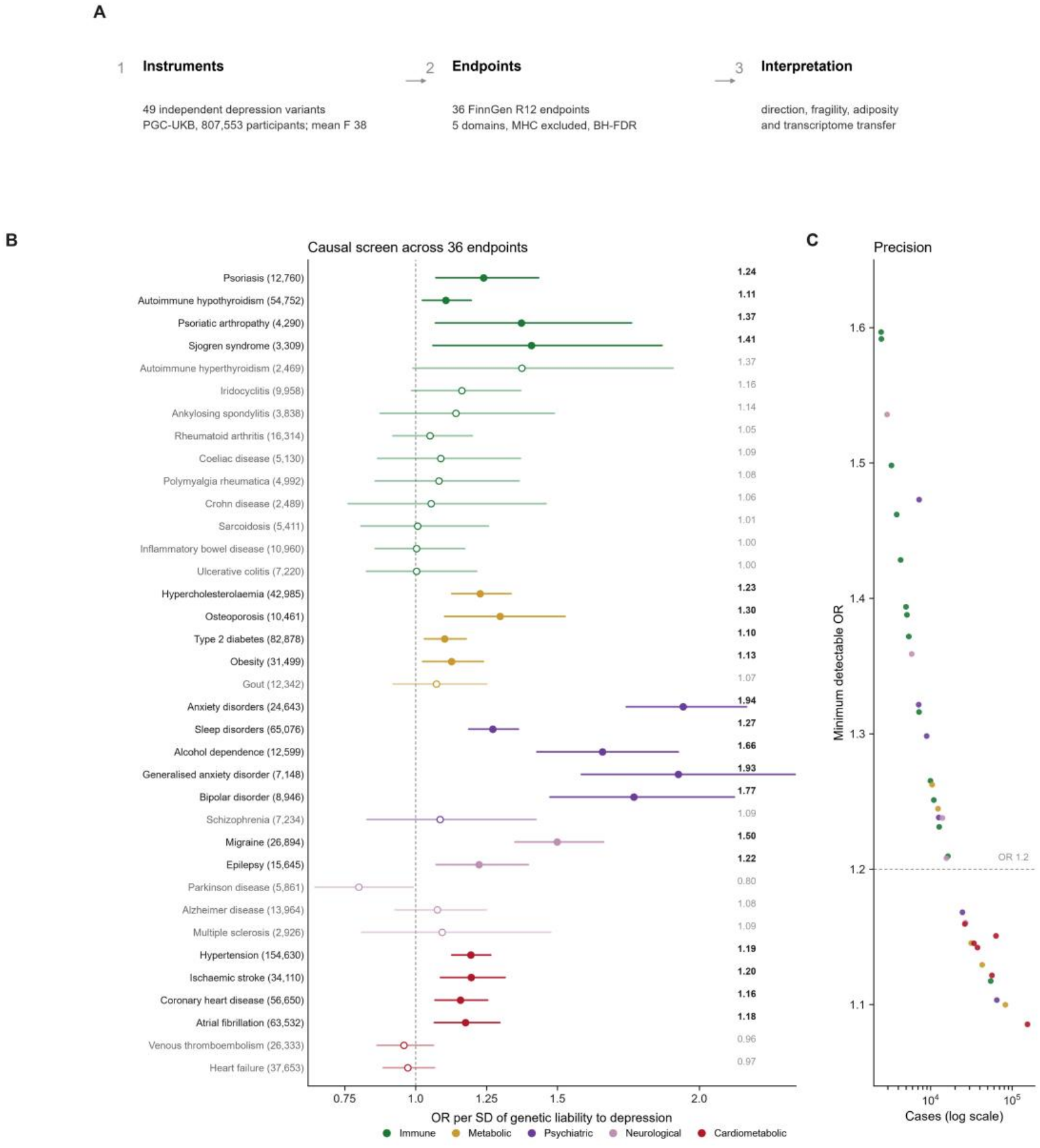
Cross-system phenome map of depression liability. (A) Design: 49 independent depression variants, 36 FinnGen endpoints across five domains, and three interpretation layers (direction, fragility, adiposity, transcriptome transfer). (B) Odds ratios and 95% confidence intervals per standard deviation of genetic liability, MHC excluded, grouped by domain and ordered by p within domain. Filled symbols and bold values mark endpoints surviving Benjamini-Hochberg correction at 5%; open symbols are not significant; numbers in brackets are case counts; the right-hand column repeats each odds ratio above its interval. (C) Minimum odds ratio detectable at 80% power against case count, coloured by domain; the dotted line marks OR 1.2.

The median detectable odds ratio was 1.24 (range 1.09-1.60), so the nineteen positives are effects above roughly 1.1 and the seventeen negatives are bounded, not absent (Figure 1C).

### 3.2. The immune domain splits, and one locus moves it

Among the fourteen immune endpoints, four were positive: psoriasis 1.24 (1.07-1.43), psoriatic arthropathy 1.37 (1.07-1.76), Sjogren syndrome 1.41 (1.06-1.87) and autoimmune hypothyroidism 1.11 (1.02-1.20). The remaining ten were null with upper bounds between 1.20 and 1.48 (Figure 2A), including rheumatoid arthritis 1.05 (0.92-1.20), inflammatory bowel disease 1.00 (0.86-1.17), ulcerative colitis 1.00, Crohn disease 1.06, multiple sclerosis 1.09 (0.88-1.36), ankylosing spondylitis 1.14, coeliac disease 1.09, sarcoidosis 1.01, polymyalgia rheumatica 1.08 and iridocyclitis 1.16. Including the MHC region changed four of these estimates and changed the sign of one: coeliac disease moved from 1.09 to 0.34, psoriasis from 1.24 to 1.25, autoimmune hypothyroidism from 1.11 to 1.05 and Sjogren syndrome from 1.41 to 1.04 (Figure 2B). A single variant, rs2232423, accounted for the coeliac shift. An MHC-inclusive analysis of coeliac disease therefore reports depression as protective, which is the opposite of the estimate obtained when the region is excluded.

**Figure 2.**
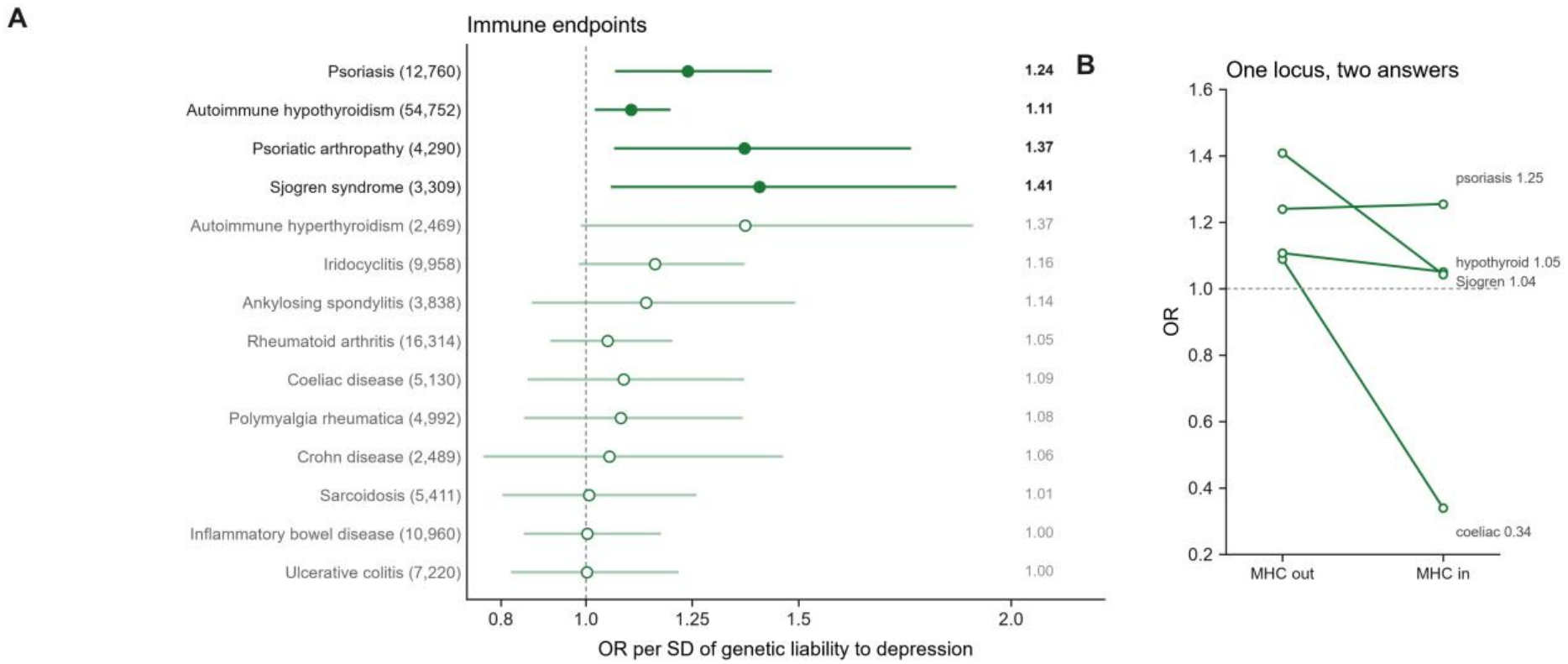
Immune endpoints and the MHC artefact. (A) The 14 immune endpoints ordered by p; filled symbols are significant after correction. (B) Estimates with and without the MHC region for the four endpoints that moved most; labels give the endpoint and its MHC-included estimate. Coeliac disease falls from 1.09 to 0.34 when the region is included, driven by rs2232423.

### 3.3. Psychiatric links run both ways, somatic links do not

Fifteen of the nineteen significant endpoints carried enough variants for a reverse analysis (4 to 95 variants, mean F 31 to 160). Five were bidirectional: anxiety (reverse OR 1.19, 1.12-1.27), alcohol dependence (1.19, 1.12-1.26), sleep disorders (1.12, 1.07-1.18), obesity (1.035, 1.013-1.058) and autoimmune hypothyroidism (1.02, 1.008-1.036). The other ten were one-way: migraine 1.00, hypertension 1.00, osteoporosis 1.01, psoriasis 1.00, hypercholesterolaemia 0.99, type 2 diabetes 0.99, ischaemic stroke 1.00, coronary heart disease 1.01, atrial fibrillation 1.01 and gout 1.00 (Figure 5). The psychiatric cluster therefore behaves like a set of traits that share liability with depression; the pain, psoriatic and cardiometabolic links behave like one-way effects.

### 3.4. Adiposity carries the cardiometabolic part of the somatic component

Two findings prompted a multivariable model. First, obesity was itself bidirectional, which places adiposity upstream of depression as well as downstream. Second, the somatic effects cluster in conditions for which adiposity is a risk factor. We therefore fitted the two-exposure model for all 18 endpoints that had survived correction and applied the classification rule stated in the Methods.

Four endpoints were adiposity-linked. Type 2 diabetes lost 84% of its excess odds (1.19 to 1.03), hypertension 48% (1.22 to 1.11), atrial fibrillation 48% (1.20 to 1.10) and coronary heart disease 33% (1.13 to 1.08); none remained significant, and the body mass index effects in the same models were 1.61, 1.36, 1.31 and 1.13. Psoriasis (1.23 to 1.16, 29%) and psoriatic arthropathy (1.33 to 1.24, 25%) fell into the borderline band and also lost significance. Hernia, which we had used as a mechanical control, was unchanged (1.11, 1.01-1.22, p = 0.03).

The remaining somatic endpoints were not attenuated: migraine (1.48), Sjogren syndrome (1.34), osteoporosis (1.22), hypercholesterolaemia (1.19), epilepsy (1.19) and ischaemic stroke (1.14) all stayed significant after adjustment, each losing less than a quarter of its excess odds (Table S18, Figure 6).

The somatic component therefore splits by vascular risk rather than by immunology: the cardiometabolic half is largely carried by adiposity, the psoriatic half is attenuated by a quarter to a third, and the pain, neurological and thyroid links are not.

### 3.5. No significant endpoint depends on one variant or one region

Across the twenty endpoints that survived correction in the full and negative-control analyses, removing any single variant or any single 10 Mb region never reversed the direction of effect and never changed significance (Figure 4C). The largest change in a point estimate was 0.17 for bipolar disorder. Endpoints with estimates close to 1.0 showed the expected noise: ulcerative colitis changed direction in 21 of 43 leave-one-variant analyses, which is what an estimate of 1.00 produces.

### 3.6. Mechanical negative controls are not all negative

Four phenotypes that have no plausible inflammatory route to depression were screened. Cataract was null (1.055, p = 0.16). Hernia (1.13, p = 5 x 10^-4^) and cholelithiasis (1.14, p = 9 x 10^-4^) were positive, and varicose veins were inverse (0.89, p = 0.014).

The hernia and cholelithiasis results were not treated as noise. Both are conditions in which intra-abdominal pressure and body mass are the established risk factors, which is why they entered the multivariable model in Section 3.4 and why hernia, whose body mass index effect is null, is the cleaner test of a direct somatic route.

### 3.7. The blood signature carries neither the cause nor the lesion

Depression and rheumatoid arthritis share 91 genes at FDR < 0.05 (57 concordant, Pearson r = 0.16 between fold changes). A 57-gene score separated cases from controls in the RA discovery cohort (AUC 0.85), an independent RA cohort (0.90) and the depression discovery cohort (0.75), and did not separate the depression validation cohort (0.46). A six-gene model trained in the discovery cohort transferred to the independent RA cohort (AUC 0.89, 95% CI 0.75-1.00), and an eight-gene model transferred to the depression cohort weakly (0.63, 0.50-0.77) (Figure 3). The causal estimate for the same pair is 1.05. A signature that separates cases from controls with an AUC of 0.85-0.90 therefore coexists with a null causal estimate, and the signature is a state marker rather than a causal or diagnostic substitute.

**Figure 3.**
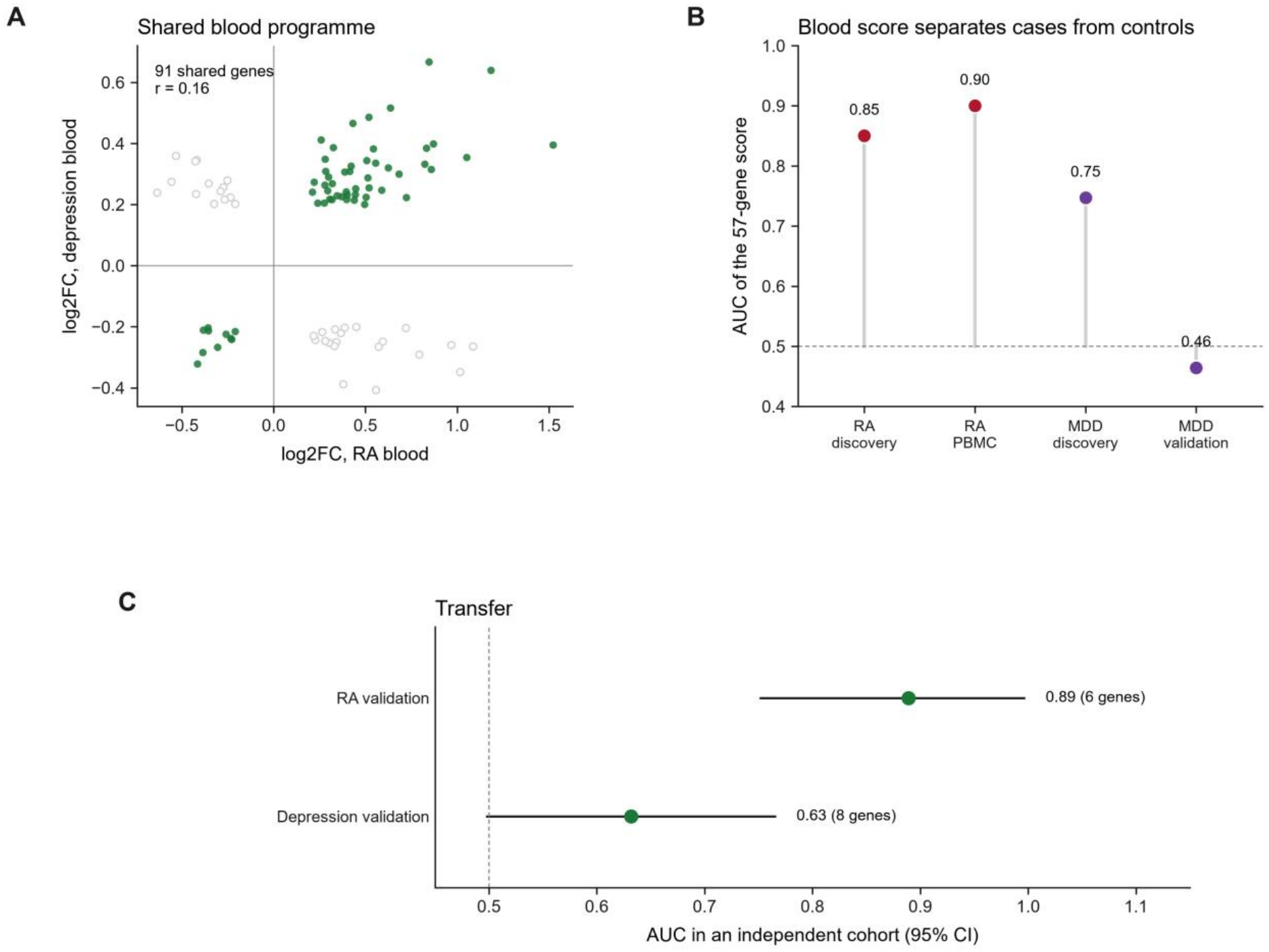
The blood signature. (A) Fold changes of the 91 shared genes in rheumatoid arthritis and depression blood; filled symbols are concordant. (B) Discrimination of the 57-gene score in four cohorts. (C) External transfer of the trained models to independent rheumatoid arthritis and depression cohorts (AUC with 95% confidence interval).

Applied to psoriatic skin, the score did not separate lesional from normal skin (AUC 0.43, p = 0.53) or lesional from uninvolved skin (0.53, p = 0.94), and only 24 of the 46 signature genes present in the skin matrix changed in the same direction as in blood (binomial p = 0.88). Individual genes did move: MMP9 rose from 6.25 to 7.79 (p = 1.2 x 10^-9^), S100A12 from 4.12 to 9.55 (p = 1.8 x 10^-21^) and ARG1 from 8.93 to 11.97 (p = 1.2 x 10^-7^) in lesions (Figure 4A, 4B).

**Figure 4.**
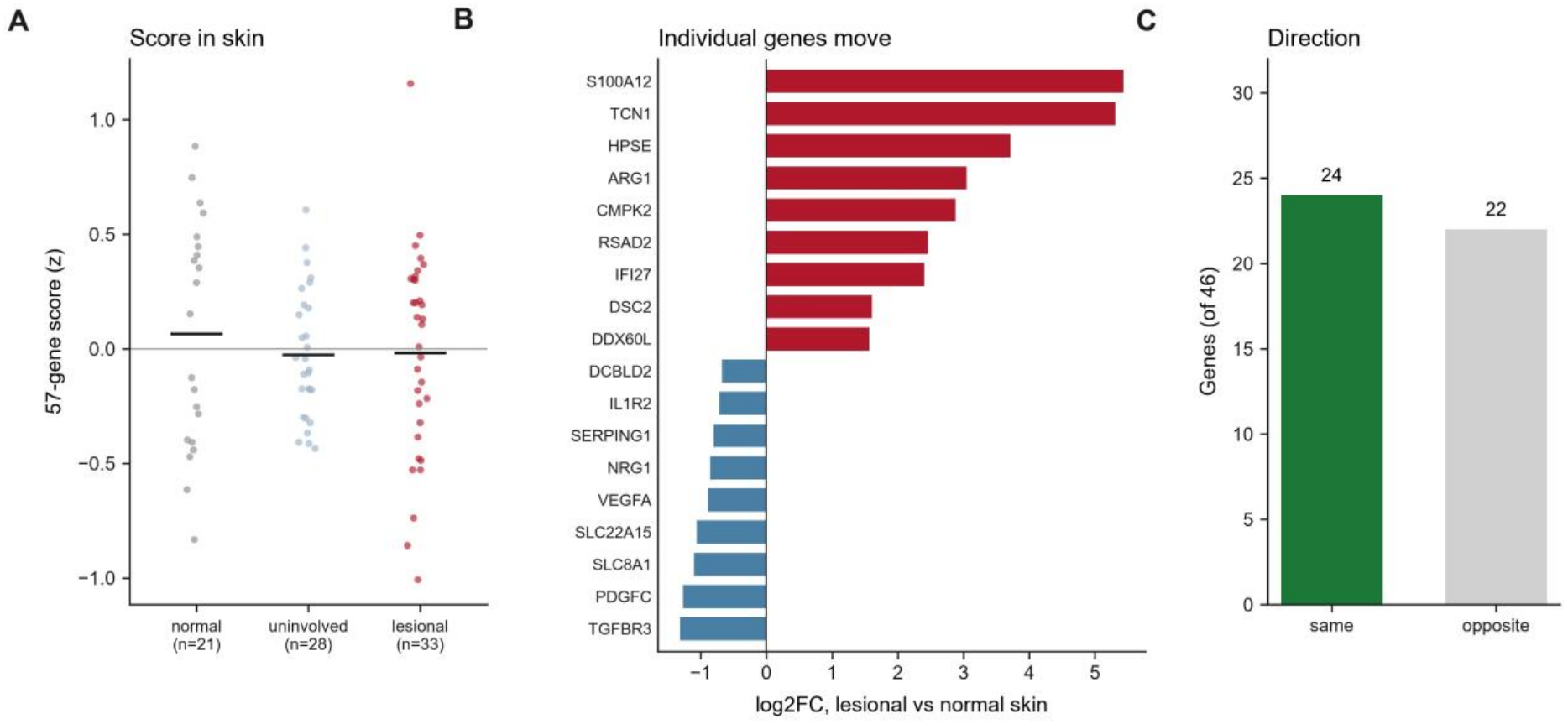
The signature does not transfer to skin. (A) The 57-gene score in normal, uninvolved and lesional psoriatic skin; horizontal bars are means. (B) The nine genes that rose most and the nine that fell most between lesion and normal skin. (C) Direction concordance between blood and skin changes.

**Figure 5.**
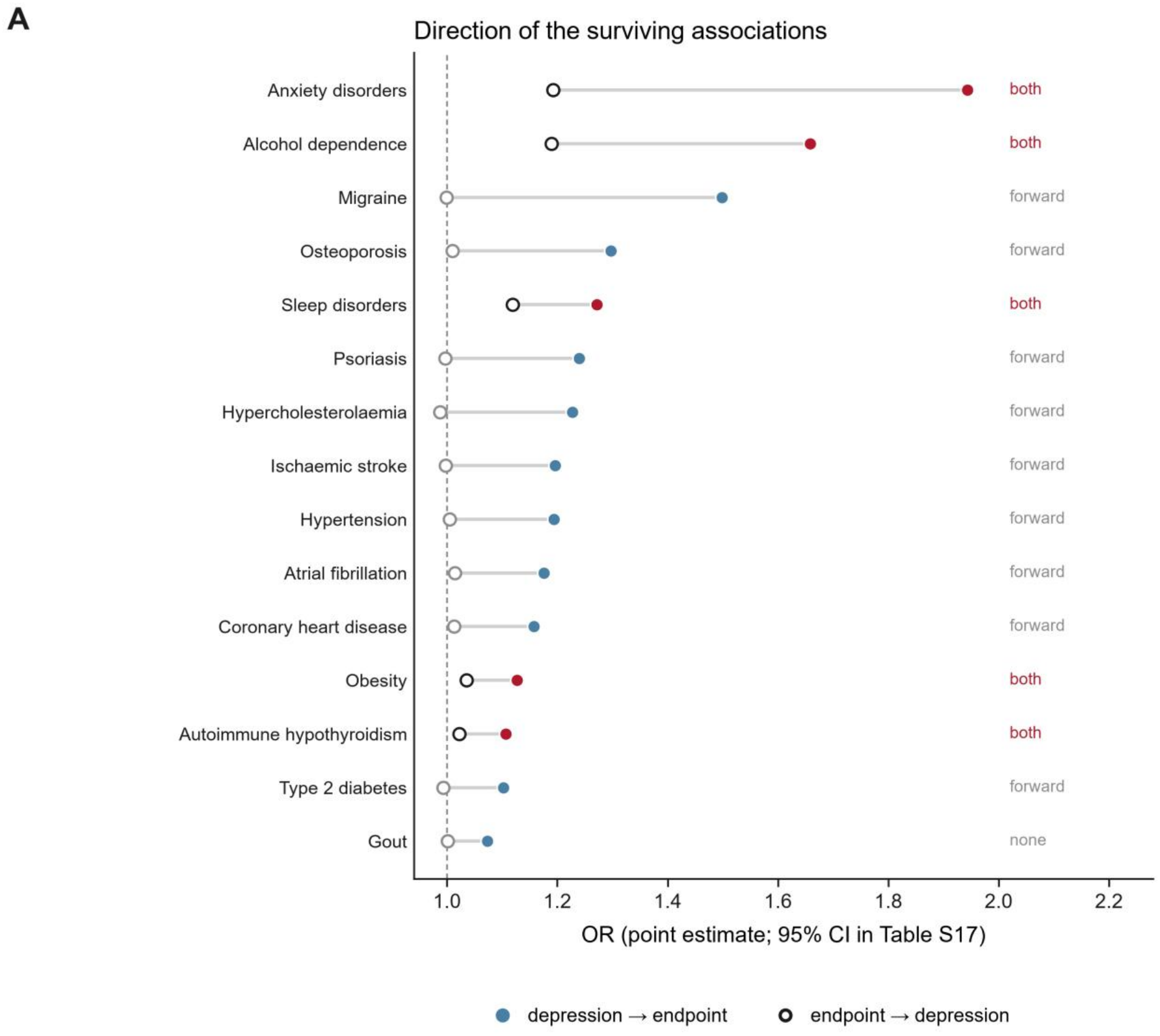
Direction of the surviving associations. Forward odds ratios (filled circles) and reverse odds ratios (open circles) for the fifteen endpoints that could be instrumented in both directions. A reverse estimate at 1.0 indicates a one-way association; the right-hand column labels each pair both, forward or none. Reverse instrument sets contained 4 to 95 independent variants.

**Figure 6.**
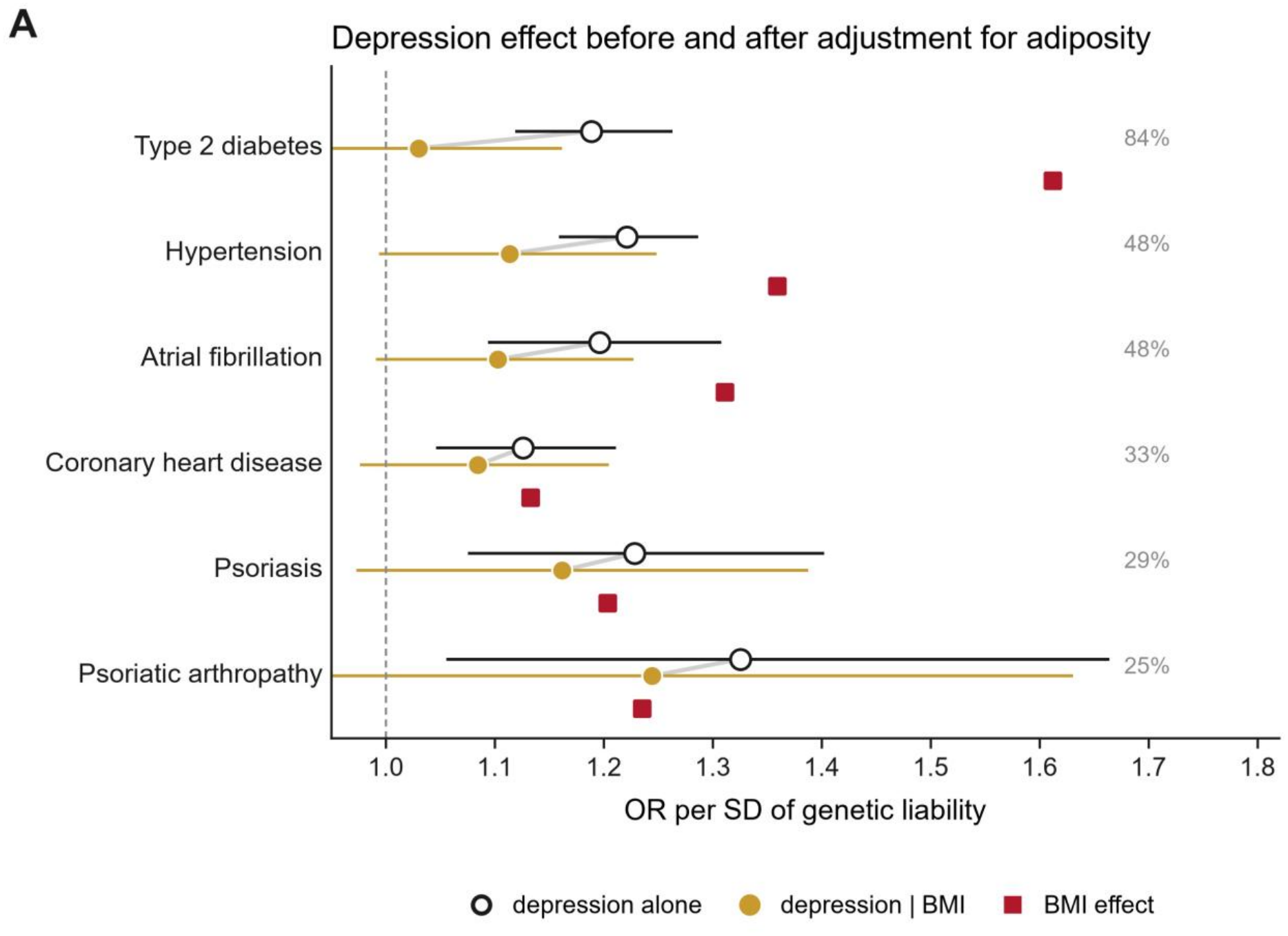
Adjustment for adiposity across every significant somatic endpoint. Open circles give the univariable estimate, filled circles the multivariable estimate conditioning on body mass index, and squares the body mass index effect in the same model; bars are 95% confidence intervals. Endpoints are ordered by the fraction of the excess odds removed: type 2 diabetes 84%, hypertension 48%, atrial fibrillation 48%, coronary heart disease 33%, psoriasis 29% and psoriatic arthropathy 25%. The first four became non-significant and psoriasis and psoriatic arthropathy lost significance; the remaining somatic endpoints, not shown, changed by less than 22% and stayed significant (Table S18).

## 4. Discussion

The map has two components (Figure 7). Psychiatric comorbidity behaves like shared liability: the effects are the largest in the study and the reverse analysis recovers them. Somatic comorbidity behaves like a small causal effect, and when every endpoint is adjusted rather than a selected subset, it divides by vascular risk: the cardiometabolic links are largely carried by adiposity, the psoriatic links are attenuated by a quarter to a third, and the pain, neurological and thyroid links are not. The classic autoimmune diseases, which carry the inflammatory narrative, are where the nulls are. Where the estimates can be compared, they replicate. The anxiety and sleep effects here (1.94 and 1.27) sit close to the UK Biobank phenome-wide estimates (1.89 and 1.59) [5], which supports treating the replication as a check rather than a discovery, and in a separate three-endpoint model cholelithiasis behaved like the cardiometabolic group (1.20 to 1.11), consistent with the adiposity mediation reported for it [6]. The one clear disagreement is ulcerative colitis, positive in the gastrointestinal screen and null here (1.00); the FinnGen and UK Biobank endpoint definitions differ, and we do not resolve it.

**Figure 7.**
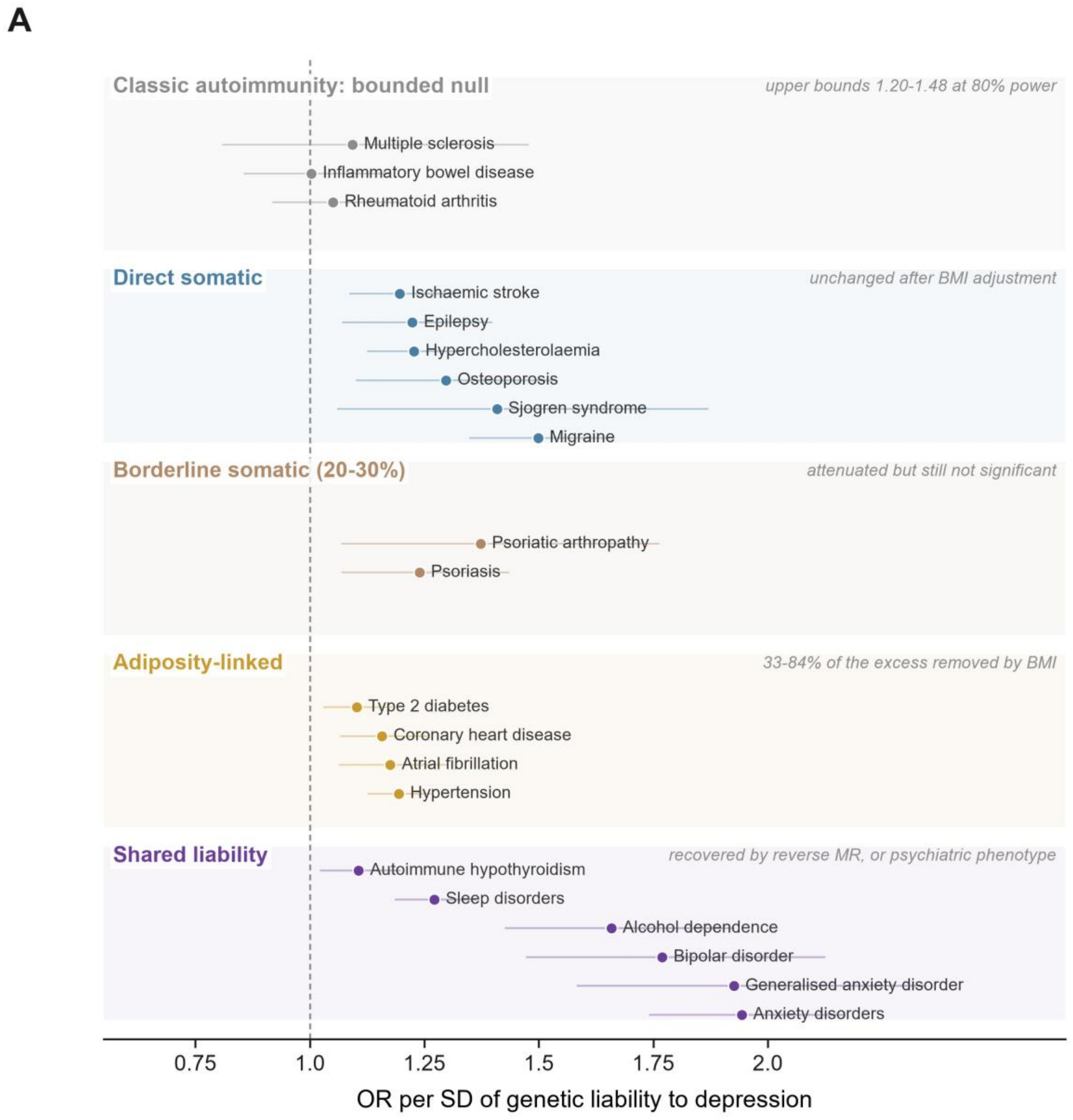
The map after adjusting every endpoint. Endpoints grouped into shared liability (reverse MR positive, or a psychiatric phenotype with no reverse instrument), adiposity-linked (33-84% of the excess odds removed by body mass index, adjusted estimate non-significant), borderline somatic (20-30% removed), direct somatic (unchanged) and classic autoimmunity (bounded null), positioned on the odds ratio axis with 95% confidence intervals. The tier for each endpoint is listed with its adjusted estimate in Table S18.

That ordering is the opposite of what the inflammation account predicts. If depression and autoimmune disease shared a causal inflammatory pathway, the strongest signals should sit in the diseases with the clearest systemic immune activation, rheumatoid arthritis, inflammatory bowel disease and multiple sclerosis, and they should be graded by inflammatory burden. Instead the nulls are precisely there, while the positives inside immunology are conditions whose pathology centres on keratinocytes, thyroid epithelium and neutrophils.

Three explanations fit. The first is mechanistic: depression liability may act on pathways shared with psoriatic and thyroid disease, and the neutrophil-degranulation programme we describe below is the candidate, and it is the axis targeted by the curcumin-psoriasis work [12]. The second is compositional: the somatic effects are small (1.1-1.2), consistent with a modest shared environmental or behavioural component rather than a specific pathway. The third is measurement: FinnGen endpoints are register-based, and a shared liability that acts on health-care contact would inflate every somatic estimate by a similar factor, which is what the clustering of somatic estimates around 1.15 suggests.

The adiposity result constrains the first explanation, and it also corrects our own earlier reading of it. When the model was fitted only to psoriasis, cholelithiasis and hernia, the psoriatic links looked like the adiposity-linked part. Fitting all 18 endpoints reverses that: the largest attenuation sits in type 2 diabetes, hypertension, atrial fibrillation and coronary disease (33-84%), while psoriasis and psoriatic arthropathy lose a quarter to a third and the pain, neurological and thyroid links barely move. A single-exposure analysis therefore attributes to depression some effect that is shared with body mass, but the shared part is vascular rather than psoriatic.

Two further results change how this literature should be read. The MHC analysis shows that one variant can move an endpoint from 1.09 to 0.34 and reverse the sign of the reported effect; any immune phenome map that does not exclude the region can manufacture a protective effect. The fragility analysis shows that the significant endpoints in this study do not depend on a single variant or region, which is the property that separates a map from a collection of associations.

The transcriptomic part carries a separate lesson. A 91-gene blood signature separates cases from controls with AUCs of 0.85-0.90 and carries no causal signal for the pair in which it performs best (1.05), and it does not survive transfer to the tissue where the causal signal is expressed (AUC 0.43) even though individual genes are strongly induced there. Blood overlap marks a shared state; it is not evidence of a shared cause and it does not describe the lesion.

### 4.1. Limitations

The instrument set explains 0.48% of the variance in depression liability, so the analysis detects effects above roughly 1.1-1.2 and cannot exclude smaller ones; the nineteen positives are therefore a lower bound on the number of affected phenotypes. All participants are of European ancestry, and the estimates do not transfer to other ancestries.

FinnGen endpoints are register-based with case definitions that vary in sensitivity, which adds noise to small effects and may bias somatic estimates toward each other.

The design is germline and cannot resolve timing; a genetic liability that acts across the life course is compatible with effects that appear only after decades of exposure.

The depression validation cohort is a lipopolysaccharide-stimulation experiment whose unstimulated arm serves as control, which limits what its null result can show.

The docking analysis used a rigid receptor without explicit metal coordination, and the re-docking RMSD exceeded 2 Å; the scores rank compounds and are not binding affinities. No wet-laboratory validation was performed.

## 5. Conclusions

Depression liability separates into a shared psychiatric component and a smaller somatic component. Within the somatic part, the cardiometabolic links are largely carried by adiposity and the psoriatic links are attenuated by a quarter to a third, while the pain, neurological and thyroid links are unchanged; the classic autoimmune diseases are bounded nulls rather than positive associations, and a single MHC variant can reverse the direction of an immune endpoint. A blood transcriptomic signature that separates cases from controls carries neither the causal estimate nor the tissue lesion.

## Supporting information

Supplementary Tables S1-S18 and STROBE-MR checklist

## Data Availability

All data are public: NCBI GEO (GSE93272, GSE98793, GSE15573, GSE19738, GSE14905), FinnGen release 12 (https://r12.finngen.fi), Edinburgh DataShare (doi:https://doi.org/10.7488/ds/2556) and the GWAS Catalog. Derived tables are provided as Supplementary Tables S1-S18. Analysis code and derived tables are archived at Zenodo (doi:https://doi.org/10.5281/zenodo.24399338).

## Author Contributions

M.C. conceived and designed the study, curated the data, performed the statistical, Mendelian randomisation and docking analyses, wrote the code, prepared the figures and drafted the manuscript. P.Y. contributed to data curation and investigation and revised the manuscript. Z.S. contributed to validation and investigation and revised the manuscript. G.Z. contributed resources and data curation and revised the manuscript. All authors read and approved the final manuscript.

## Institutional Review Board Statement

Not applicable. All data are de-identified and publicly available.

## Informed Consent Statement

Not applicable.

## Data Availability Statement

The data are publicly available in NCBI GEO (GSE93272, GSE98793, GSE15573, GSE19738, GSE14905), FinnGen release 12 (https://r12.finngen.fi), Edinburgh DataShare (doi:10.7488/ds/2556) and the GWAS Catalog. Derived tables are provided as Supplementary Tables S1-S18; the analysis code is archived at Zenodo (doi:10.5281/zenodo.24399338).

## Use of Generative AI

Large language model-based assistants (DeepSeek models accessed through a coding agent) were used to write and debug the analysis code, to run the figure and document pipelines, and to draft and edit the English text. The study design, endpoint selection, the adjudication rule and the interpretation were set by the authors; every reported number was recomputed from the deposited scripts and checked against the source tables, and no AI tool fabricated or modified data. The authors take full responsibility for the content.

