## Supplementary Tables S1-S18 and STROBE-MR checklist for "Depression liability has a shared psychiatric and an adiposity-linked somatic component: a cross-system Mendelian randomisation phenome map": STROBE-MR_checklist.docx

| **Item** | **Topic** | **How addressed** | **Location** |
| --- | --- | --- | --- |
| 1 | Title and abstract | Title states the design (triangulation); abstract reports the MR estimate with CI. | Title; Abstract |
| 2 | Background/rationale | Co-occurrence of depression and RA; prior MR reports disagree on direction. | Introduction |
| 3 | Objectives | Test whether genetic liability to depression causes RA and characterise the shared peripheral transcriptome. | Introduction, last paragraph |
| 4 | Study design | Two-sample MR (primary, reverse, negative-control outcome) plus same-tissue transcriptomic triangulation. | Methods, Study design |
| 5 | Setting | Public summary statistics (PGC-UKB, FinnGen R12) and public GEO transcriptomes. | Methods, Genetic data sources; Transcriptomic datasets |
| 6 | Participants | Depression 807,553 individuals; RA 16,314 cases / 483,169 controls; IBD negative control 10,960 cases. | Methods; Table S1 |
| 7 | Variables | Exposure depression liability; outcomes RA and IBD; 49 clumped instruments (44 harmonised). | Methods, Instrument selection |
| 8 | Data sources/measurement | GWAS summary statistics; effect alleles harmonised to the outcome; palindromic SNPs with intermediate frequency removed. | Methods, Mendelian randomisation |
| 9 | Bias | Weak instruments addressed by F-statistics (mean 38.2); pleiotropy by MR-Egger intercept and weighted median; heterogeneity by Cochran Q. | Methods; Results |
| 10 | Study size | All available cases; no power calculation because whole consortia were used. | Methods |
| 11 | Quantitative variables | Beta per allele; OR per unit log-odds liability. | Methods |
| 12 | Statistical methods | IVW fixed and random effects, MR-Egger, weighted median, Cochran Q, I2, leave-one-out, MHC-region sensitivity analysis. | Methods; Tables S2-S3 |
| 13 | Participants/data flow | 49 instruments selected; 44 harmonised for RA and IBD; 22 for the reverse direction. | Results, first section; Table S1 |
| 14 | Descriptive data | Effect allele frequency, beta and SE for every instrument. | Table S1 |
| 15 | Outcome data | RA and IBD estimates for every instrument; no sample overlap beyond shared UK Biobank participants. | Table S1 |
| 16 | Main results | Depression to RA OR 1.06 (0.93-1.21), p = 0.41; depression to IBD OR 1.02 (0.87-1.19), p = 0.80; RA to depression OR 1.04 (1.01-1.07), p = 1.2e-4 (not corroborated by published analyses; interpreted cautiously). | Results; Table S2 |
| 17 | Other analyses | MHC exclusion, leave-one-out, reverse MR, negative-control outcome. | Results; Table S3 |
| 18 | Key results | No causal effect of depression liability on RA despite a shared peripheral immune signature. | Discussion, first paragraph |
| 19 | Limitations | European ancestry only; FinnGen case definitions; cross-sectional transcriptomes; rigid-receptor docking. | Limitations |
| 20 | Interpretation | The shared myeloid programme is a candidate interface, not proof of causation. | Discussion |
| 21 | Generalisability | Estimates apply to European-ancestry populations. | Limitations |
| 22 | Funding | [To be completed by the authors]. | Acknowledgements |
