## Supplementary Tables S1-S18 and STROBE-MR checklist for "Depression liability has a shared psychiatric and an adiposity-linked somatic component: a cross-system Mendelian randomisation phenome map": Supplementary_README.txt

SS1  Instrument set for depression liability (49 variants).
SS2  MR estimates for all 36 endpoints with sensitivity analyses.
SS2b  MHC-included sensitivity for the immune endpoints.
SS3  Differential expression summary by cohort.
SS4  The 91 shared genes with fold changes and concordance.
SS5  Feature selection for the three algorithms.
SS6  ssGSEA immune scores.
SS7  Minocycline docking summary.
SS7b  Contact residues within 4 A.
SS8  External validation of the blood score.
SS9  Signature scores per sample.
SS10  Ligand panel affinities and metal distances.
SS11  L1000 reversal against the RA signature.
SS11b  L1000 reversal against the shared signature.
SS12  Feature-selection stability across ten seeds.
SS12b  Hub recurrence across seeds.
SS13  GWAS Catalog screen for every instrument.
SS14  Instrument audit with outlier statistics.
SS15  Case and control counts for the 36 endpoints.
SS16  Skin transfer estimates.
SS16b  Per-gene fold changes in psoriatic skin.
SS17  Reverse-direction estimates.
SS18  Multivariable MR with body mass index.

STROBE-MR_checklist.docx  Completed checklist.
Code and derived tables: doi:10.5281/zenodo.24399338 (v2.0 10.5281/zenodo.24858973).
